# Predictive Value of Diaphragmatic Dysfunction for Prognosis in Subacute Ischemic Stroke

**DOI:** 10.64898/2026.12.19.26370968

**Authors:** Wang Daming, Wei Shuang, Mao Lin, Guo Dazhi, Wang Juehan, Hong Hong, Cao Xiaorong, Wang Shen, Zou Liliang, Wang Li, Chao Min, Chen Zuobing

## Abstract

**Background and Objective:** Diaphragmatic dysfunction is common after ischemic stroke, but its prognostic significance in the subacute phase is unclear. We investigated whether diaphragmatic ultrasound parameters independently predict functional outcome in subacute ischemic stroke and developed a prediction model.

**Methods:** In this retrospective cohort study at a single academic rehabilitation center, we enrolled 105 consecutive patients with first-ever ischemic stroke at least 1 week from onset who completed diaphragmatic ultrasound and arterial blood gas analysis. Diaphragmatic excursion, thickness, and thickening fraction were measured by a single blinded sonographer. The primary outcome was poor functional prognosis at discharge, defined as Barthel Index (BI) <60. Logistic regression identified independent predictors and constructed a nomogram. Discrimination was assessed by area under the receiver operating characteristic curve (AUC).

**Results:** Among 105 patients (median age 68 years [IQR 57–76]; 35.2% female), multivariable logistic regression identified neutrophil-to-lymphocyte ratio (NLR) (OR = 2.77, 95% CI: 1.27–6.04; P = .010) and baseline NIHSS score (OR = 1.51, 95% CI: 1.15–1.98; P = .003) as independent predictors of poor prognosis. The nomogram incorporating these variables along with diaphragmatic displacement amplitude, age, and creatinine achieved an AUC of 0.924 (sensitivity 0.81, specificity 0.91), exceeding any single indicator (AUC range 0.617–0.846).

**Discussion:** NLR and NIHSS score independently predict subacute ischemic stroke prognosis; the derived nomogram outperforms individual indicators. Limitations include single-center retrospective design, short outcome window (4–6 weeks), and lack of external validation.

**Classification of Evidence:** This study provides Class III evidence that diaphragmatic displacement amplitude independently predicts poor functional outcome in subacute ischemic stroke.

## INTRODUCTION

Diaphragmatic dysfunction occurs in approximately 40%– 60% of patients after ischemic stroke, and hypoxemia in approximately 61%.[1] It is most common in patients with severe neurologic deficits or comorbid metabolic and inflammatory disease.[2] In the subacute phase, oropharyngeal dysfunction, cognitive impairment, and mobility restriction make routine pulmonary function and diaphragmatic ultrasound assessment difficult,[3] contributing to limited clinical awareness of diaphragmatic dysfunction and its impact on rehabilitation prognosis.

Diaphragmatic weakness is positively associated with stroke-associated pneumonia (SAP).[4] Diaphragmatic dysfunction may mediate the relationship between stroke and SAP, with dysphagia, inflammation, and immune suppression modifying this association. However, the relationships among diaphragmatic dysfunction, mediating factors, and prognosis remain unclear.

We therefore examined diaphragmatic parameters in patients with subacute ischemic stroke, analyzed their associations with hypoxemia, dysphagia, SAP, and inflammatory markers, and determined predictive strength and cutoff values through regression modeling to inform rehabilitation interventions.

## METHODS

### Patients

We enrolled 105 patients with first-ever ischemic stroke admitted to the Department of Rehabilitation Medicine at our hospital between January 2022 and December 2023 who completed diaphragmatic ultrasound and arterial blood gas analysis. There were 37 women (35.2%); median age was 68 years (IQR 57–76).

Inclusion criteria were: diagnosis of ischemic stroke according to the Fourth National Conference on Cerebrovascular Diseases criteria[5]; first-ever stroke; and at least 1 week from onset. Acute infarction was confirmed by diffusion-weighted imaging with a single vascular territory lesion. Exclusion criteria were severe degenerative neurologic disease, heart failure, respiratory failure, liver cirrhosis, or renal disease before stroke onset.

All patients received conventional rehabilitation 3–5 times weekly for at least 10 sessions. The study was approved by the hospital ethics committee (IIT20240606B). All participants provided written informed consent.

### Diaphragmatic Assessment

Ultrasound was performed using a portable Mindray M9 system (Mindray, Shenzhen, China) with 7–12 MHz (thoracic) and 3–5 MHz (abdominal) probes, with patients supine during quiet breathing.

A high-frequency linear probe was placed longitudinally between the intercostal spaces along the anterior axillary line, starting at the 8th–9th intercostal space and moving cephalad. The “curtain sign” was used as the landmark. M-mode images were captured, and the superior and inferior diaphragmatic borders (pleura and peritoneum) were identified. Maximum inspiratory and minimum expiratory thickness were measured; the latter was recorded as diaphragmatic thickness. Thickening fraction (TF) was calculated as [(inspiratory thickness − expiratory thickness)/expiratory thickness].[6] Bilateral assessment was performed; hemiplegic-side measurements were used in principle, with right-sided measurements substituted when left-sided image quality was inadequate.

A low-frequency probe was placed longitudinally over the right subcostal region at the midclavicular line to visualize diaphragmatic movement posterior to the liver. M-mode images were captured, and vertical displacement was measured as diaphragmatic excursion.

All measurements were performed by one rehabilitation physician with >10 years of experience, blinded to clinical data and group allocation. The same ultrasound system and constant probe frequency, gain, and depth settings were used throughout. Each parameter was measured 3 times, and the average was used. Measurements deviating from the mean by >10% were excluded and remeasured.

### Clinical Assessment

Stroke risk factors, including chronic lung disease and smoking history, were recorded. Neurologic deficits were assessed by NIHSS.[6,7] Motor patterns were assessed by Brunnstrom staging. Complications recorded included delirium, post-stroke shoulder pain, dysphagia, SAP (confirmed by chest CT), and gastroparesis (defined by nasogastric tube feeding). Serum inflammatory markers included white blood cell count, neutrophil-to-lymphocyte ratio (NLR), C-reactive protein, and procalcitonin. Thrombotic activity was assessed by D-dimer. Nutritional status was assessed by prealbumin and creatinine. Cardiac, hepatic, and renal function were represented by brain natriuretic peptide, total bilirubin, and creatinine, respectively. Hypoxemia parameters included arterial oxygen partial pressure, carbon dioxide partial pressure, oxygenation index, and alveolar-arterial oxygen gradient. Key treatments included high-flow oxygen and reperfusion therapy.

At discharge, activities of daily living were assessed by Barthel Index (BI) and overall prognosis by modified Rankin Scale (mRS). BI 0–55 was defined as poor prognosis and BI ≥60 as good prognosis; mRS ≥3 as poor prognosis and mRS 0–2 as good prognosis.

### Statistical Analysis

Data were analyzed with SPSS 22.0. Continuous variables are presented as median (IQR) and compared by Mann-Whitney U test; binary and ordinal data were compared by Wilcoxon rank-sum test. Variables with P ≤ 0.2 in univariable analysis and parameters from different clinical dimensions, including diaphragmatic ultrasound indicators, were entered into multivariable linear regression. R software was used to construct nomograms and compare model performance. Calibration was assessed by calibration curves and Hosmer-Lemeshow goodness-of-fit test (P >0 .05 indicating adequate calibration). ROC curves assessed predictive value, with the largest AUC considered optimal, and corresponding sensitivity and specificity determined. Two-sided P < 0.05 was considered significant.

## RESULTS

### Baseline Characteristics

In univariable analysis by ADL outcome (BI cutoff 60) (Table 1), patients in the good prognosis group were younger, though not significantly so. No significant between-group differences were found for chronic lung disease. Good prognosis patients had milder neurologic deficits (NIHSS), more advanced Brunnstrom stages, and smaller lesion volumes (all P < .05). Longer disease duration was associated with better prognosis. Dysphagia and gastroparesis were more common in the poor prognosis group (P < .05). SAP was more common in the good prognosis group and delirium in the poor prognosis group, but neither reached significance. White blood cell count, NLR, and C-reactive protein were significantly higher in the poor prognosis group; D-dimer did not differ. Lower creatinine was more common in the poor prognosis group (P < .05), whereas pre-albumin did not differ. Cardiac and hepatic markers, high-flow oxygen, and reperfusion therapy did not differ significantly.

**Table 1.**
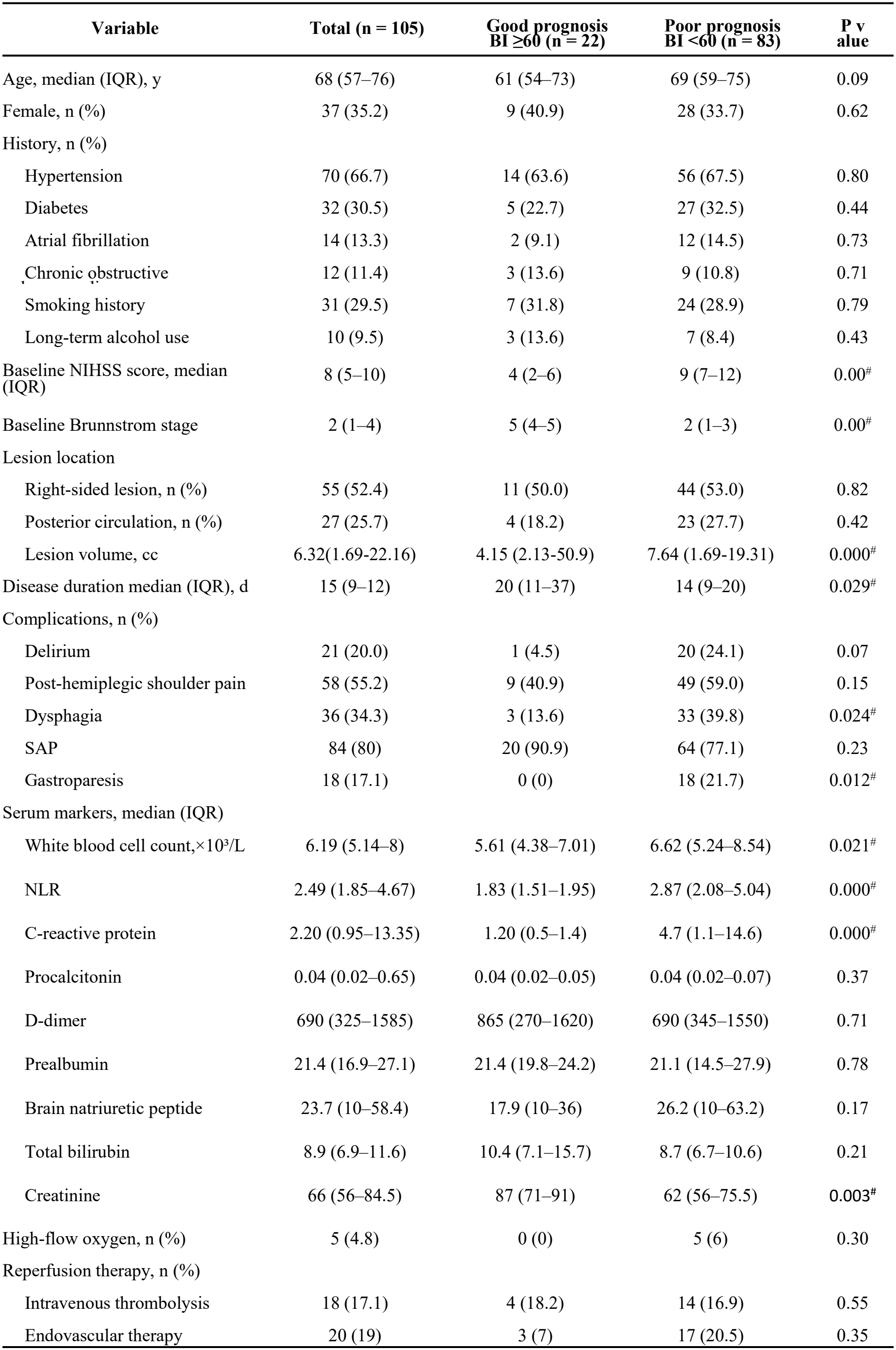
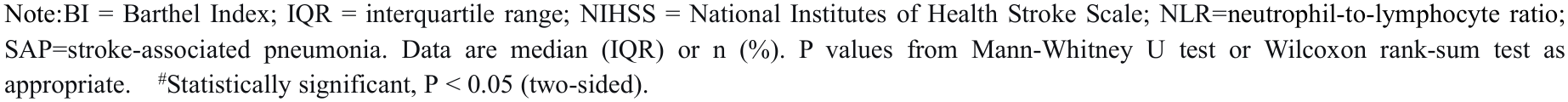
Baseline Characteristics.

| **Variable** | **Total (n = 105)** | **Good prognosis BI ≥60 (n = 22)** | **Poor prognosis BI <60 (n = 83)** | **P value** |
|---|---|---|---|---|
| Age, median (IQR), y | 68 (57–76) | 61 (54–73) | 69 (59–75) | 0.09 |
| Female, n (%) | 37 (35.2) | 9 (40.9) | 28 (33.7) | 0.62 |
| History, n (%) |  |  |  |  |
| Hypertension | 70 (66.7) | 14 (63.6) | 56 (67.5) | 0.80 |
| Diabetes | 32 (30.5) | 5 (22.7) | 27 (32.5) | 0.44 |
| Atrial fibrillation | 14 (13.3) | 2 (9.1) | 12 (14.5) | 0.73 |
| Chronic obstructive [illegible] | 12 (11.4) | 3 (13.6) | 9 (10.8) | 0.71 |
| Smoking history | 31 (29.5) | 7 (31.8) | 24 (28.9) | 0.79 |
| Long-term alcohol use | 10 (9.5) | 3 (13.6) | 7 (8.4) | 0.43 |
| Baseline NIHSS score, median (IQR) | 8 (5–10) | 4 (2–6) | 9 (7–12) | 0.00<sup>#</sup> |
| Baseline Brunnstrom stage | 2 (1–4) | 5 (4–5) | 2 (1–3) | 0.00<sup>#</sup> |
| Lesion location |  |  |  |  |
| Right-sided lesion, n (%) | 55 (52.4) | 11 (50.0) | 44 (53.0) | 0.82 |
| Posterior circulation, n (%) | 27 (25.7) | 4 (18.2) | 23 (27.7) | 0.42 |
| Lesion volume, cc | 6.32(1.69-22.16) | 4.15 (2.13-50.9) | 7.64 (1.69-19.31) | 0.000<sup>#</sup> |
| Disease duration median (IQR), d | 15 (9–12) | 20 (11–37) | 14 (9–20) | 0.029<sup>#</sup> |
| Complications, n (%) |  |  |  |  |
| Delirium | 21 (20.0) | 1 (4.5) | 20 (24.1) | 0.07 |
| Post-hemiplegic shoulder pain | 58 (55.2) | 9 (40.9) | 49 (59.0) | 0.15 |
| Dysphagia | 36 (34.3) | 3 (13.6) | 33 (39.8) | 0.024<sup>#</sup> |
| SAP | 84 (80) | 20 (90.9) | 64 (77.1) | 0.23 |
| Gastroparesis | 18 (17.1) | 0 (0) | 18 (21.7) | 0.012<sup>#</sup> |
| Serum markers, median (IQR) |  |  |  |  |
| White blood cell count,×10<sup>3</sup>/L | 6.19 (5.14–8) | 5.61 (4.38–7.01) | 6.62 (5.24–8.54) | 0.021<sup>#</sup> |
| NLR | 2.49 (1.85–4.67) | 1.83 (1.51–1.95) | 2.87 (2.08–5.04) | 0.000<sup>#</sup> |
| C-reactive protein | 2.20 (0.95–13.35) | 1.20 (0.5–1.4) | 4.7 (1.1–14.6) | 0.000<sup>#</sup> |
| Procalcitonin | 0.04 (0.02–0.65) | 0.04 (0.02–0.05) | 0.04 (0.02–0.07) | 0.37 |
| D-dimer | 690 (325–1585) | 865 (270–1620) | 690 (345–1550) | 0.71 |
| Prealbumin | 21.4 (16.9–27.1) | 21.4 (19.8–24.2) | 21.1 (14.5–27.9) | 0.78 |
| Brain natriuretic peptide | 23.7 (10–58.4) | 17.9 (10–36) | 26.2 (10–63.2) | 0.17 |
| Total bilirubin | 8.9 (6.9–11.6) | 10.4 (7.1–15.7) | 8.7 (6.7–10.6) | 0.21 |
| Creatinine | 66 (56–84.5) | 87 (71–91) | 62 (56–75.5) | 0.003<sup>#</sup> |
| High-flow oxygen, n (%) | 5 (4.8) | 0 (0) | 5 (6) | 0.30 |
| Reperfusion therapy, n (%) |  |  |  |  |
| Intravenous thrombolysis | 18 (17.1) | 4 (18.2) | 14 (16.9) | 0.55 |
| Endovascular therapy | 20 (19) | 3 (7) | 17 (20.5) | 0.35 |

Note:BI = Barthel Index; IQR = interquartile range; NIHSS = National Institutes of Health Stroke Scale; NLR=neutrophil-to-lymphocyte ratio; SAP=stroke-associated pneumonia. Data are median (IQR) or n (%). P values from Mann-Whitney U test or Wilcoxon rank-sum test as appropriate. <sup>#</sup>Statistically significant, P < 0.05 (two-sided).

### Diaphragmatic Ultrasound and Hypoxemia Parameters

By BI grouping, diaphragmatic displacement amplitude and alveolar-arterial oxygen gradient were smaller in the good prognosis group (P < .05).

### Multivariable Models and Nomogram

Multivariable logistic regression was performed in three sequential models ( Table 3-4 and Figure 2-3). Model 1 (age + dysphagia + creatinine + NLR) significantly predicted poor ADL outcome (Pseudo R^2^= 0.287, AUC = 0.854), with creatinine (β=−0.035, P =.032) and NLR (β= 1.124, P = .005) as significant predictors. Adding diaphragmatic displacement amplitude (DDA) yielded Model 2 (Pseudo R^2^= 0.297, AUC = 0.865), which did not significantly improve prediction over Model 1 (likelihood ratio test: χ^2^= 1.10, P = .29). Adding baseline NIHSS score yielded Model 3 (Pseudo R^2^= 0.440, AUC = 0.923), which significantly improved prediction over Model 2 (χ^2^= 15.45, P < .001). In Model 3, NLR (β= 1.019, P = .010; OR = 2.77, 95% CI: 1.27–6.04) and baseline NIHSS (β= 0.412, P = .003; OR = 1.51, 95% CI: 1.15 – 1.98) were independent predictors of poor prognosis; DDA (β= 0.173, P = .43), age ( β= 0.030, P = .20), creatinine ( β = − 0.008, P=.70), and dysphagia ( β = − 0.410, P=.67) did not reach statistical significance.

**Table 2.** Diaphragmatic ultrasound and blood gas parameters by prognosis.

| **Variable** | **BI ≥60（n=22）** | **BI＜60(n=83)** | **P value** |
|---|---|---|---|
| **Diaphragmatic ultrasound parameters, median (IQR)** |  |  |  |
| Excursion, cm | 1.33 (1.08–1.48) | 1.25(0.98–1.54) | 0.592 |
| Thickness, cm | 0.21(0.18–0.23) | 0.22(0.20–0.26) | 0.218 |
| Thickening fraction | 0.19 (0.12–0.25) | 0.20(0.15–0.28) | 0.278 |
| Displacement amplitude, intercostal spaces | 2 (1–3.25) | 3(2–4) | 0.034<sup>#</sup> |
| **Blood gas analysis parameters, median (IQR)** |  |  |  |
| PaO<sub>2</sub>, mm Hg | 98 (84–106) | 92(83–107) | 0.984 |
| PaCO<sub>2</sub>, mm Hg | 39 (38–41) | 39(36–42) | 0.369 |
| Oxygenation index | 412 (355–443) | 327(285–403) | 0.063 |
| Alveolar-arterial oxygen gradient | 20 (0–55) | 59(22–78) | 0.017<sup>#</sup> |

Note:BI = Barthel Index; IQR = interquartile range; PaO<sub>2</sub> = partial pressure of arterial oxygen; PaCO<sub>2</sub> = partial pressure of arterial carbon dioxide. P values from Mann-Whitney U test. <sup>#</sup>Statistically significant, P < 0.05 (two-sided).

**Table 3.** Model comparison.

| **Model<br>（Variables included）** | **Residual sum of squares** | **df** | **R²** | **ΔR²** | **F change** | **df1** | **df2** | **P value<br>(F change)** |
|---|---|---|---|---|---|---|---|---|
| Model 1 (Age + dysphagia + creatinine + NLR) | --- | 4 | 0.287 | --- | --- | --- | --- | <0.001 |
| Model 2 (Model 1 + DDA) | --- | 5 | 0.297 | 0.010 | 1.10 | 1 | 100 | 0.29 |
| Model 3 (Model 2 + NIHSS) | --- | 6 | 0.440 | 0.143 | 15.45 | 1 | 99 | <0.001 |

Note: Model 1 variables = age + dysphagia + creatinine + NLR; Model 2 variables = Model 1 + diaphragmatic displacement amplitude（DDA）; Model 3 variables = Model 2 + baseline NIHSS score. In the final model (Model 3), baseline NIHSS score was the strongest prognostic predictor (β= 0.023, P= .002); age, NLR, and DDA were independent risk factors; creatinine was a protective factor.
DDA= diaphragmatic displacement amplitude; NLR= neutrophil-to-lymphocyte ratio; NIHSS = National Institutes of Health Stroke Scale.

**Table 4.** Multivariable Logistic Regression model (Model 3).

| **Variable** | **β** | **SE** | **Wald χ<sup>2</sup>** | **P value** | **OR** | **95% CI** |
|---|---|---|---|---|---|---|
| Constant | -5.699 | 2.700 | -2.11 | 0.035 | 0.003 | [0.000, 0.666] |
| Age | 0.030 | 0.023 | 1.30 | 0.195 | 1.030 | [0.985, 1.078] |
| Dysphagia | -0.410 | 0.957 | -0.43 | 0.668 | 0.663 | [0.102, 4.330] |
| Creatinine | -0.008 | 0.020 | -0.38 | 0.701 | 0.992 | [0.953, 1.033] |
| NLR | 1.019 | 0.397 | 2.56 | 0.010 | 2.770 | [1.271, 6.038] |
| DDA | 0.173 | 0.220 | 0.79 | 0.432 | 1.189 | [0.772, 1.832] |
| NIHSS | 0.412 | 0.137 | 3.01 | 0.003 | 1.510 | [1.154, 1.975] |

Note: Model 3 included age, dysphagia, creatinine, NLR, DDA, and NIHSS. NLR (P = .010) and NIHSS (P = .003) were independent predictors of poor ADL outcome. Pseudo R<sup>2</sup> = 0.440; AUC = 0.924. β = regression coefficient; SE = standard error; OR = odds ratio; CI = confidence interval; ADL = activities of daily living; DDA = diaphragmatic displacement amplitude; NLR = neutrophil-to-lymphocyte ratio.

**Figure 1.**
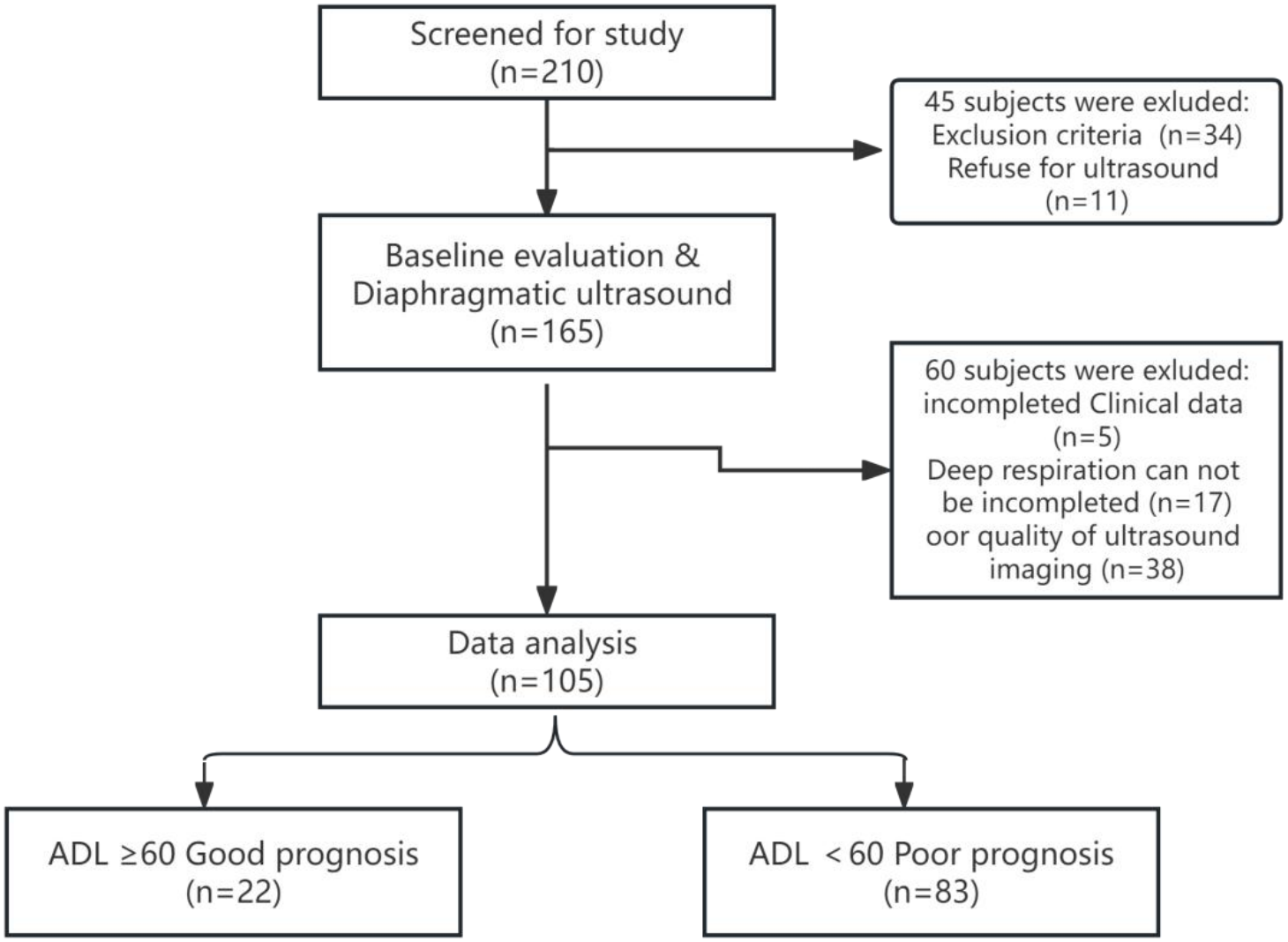
Study flowchart.

**Figure 2.**
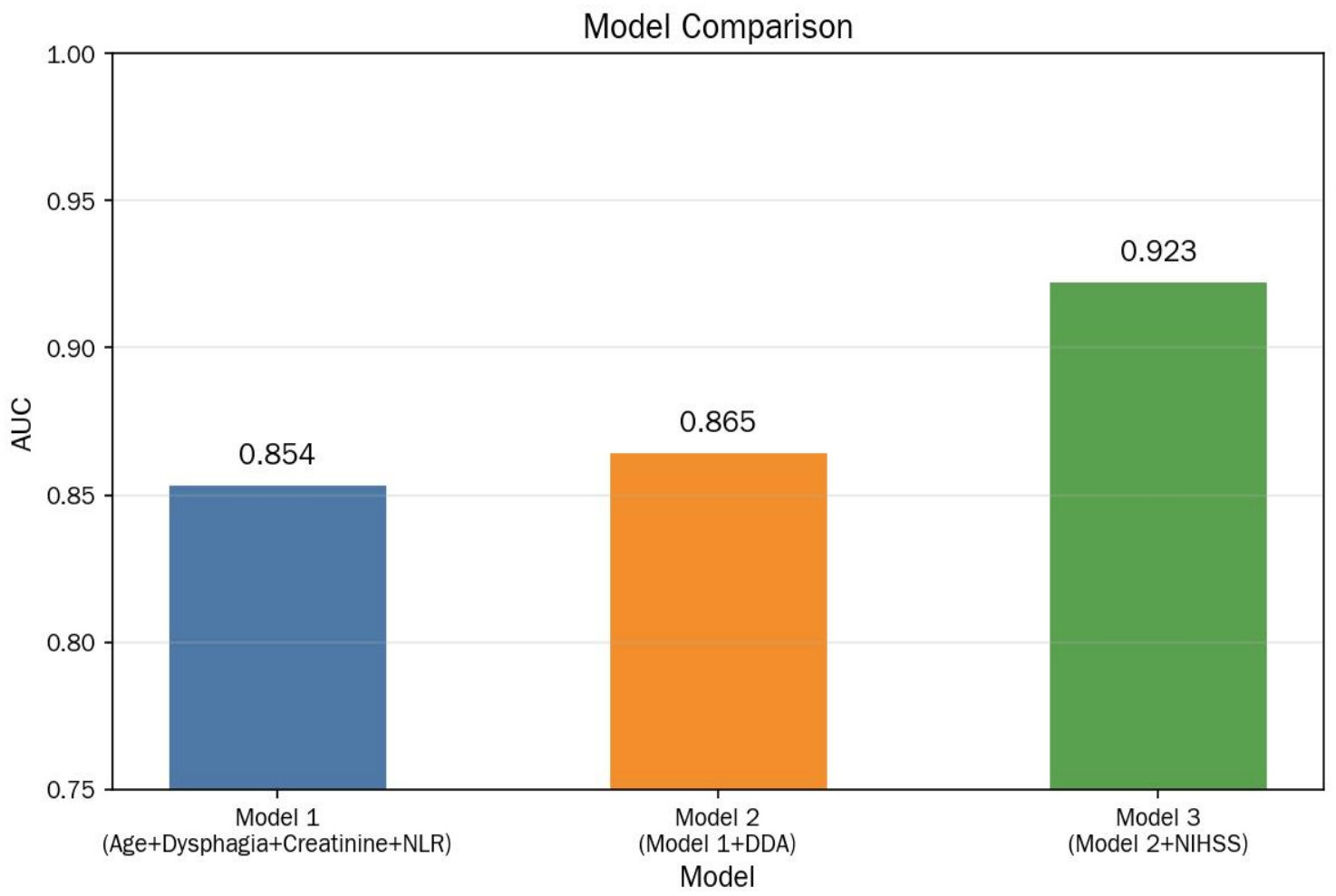
Model Comparison. Note:AUC =area under the curve; NLR=neutrophil-to-lymphocyte ratio; DDA= diaphragmatic displacement amplitudeL NIHSS = National Institutes of Health Stroke Scale.

**Figure3.**
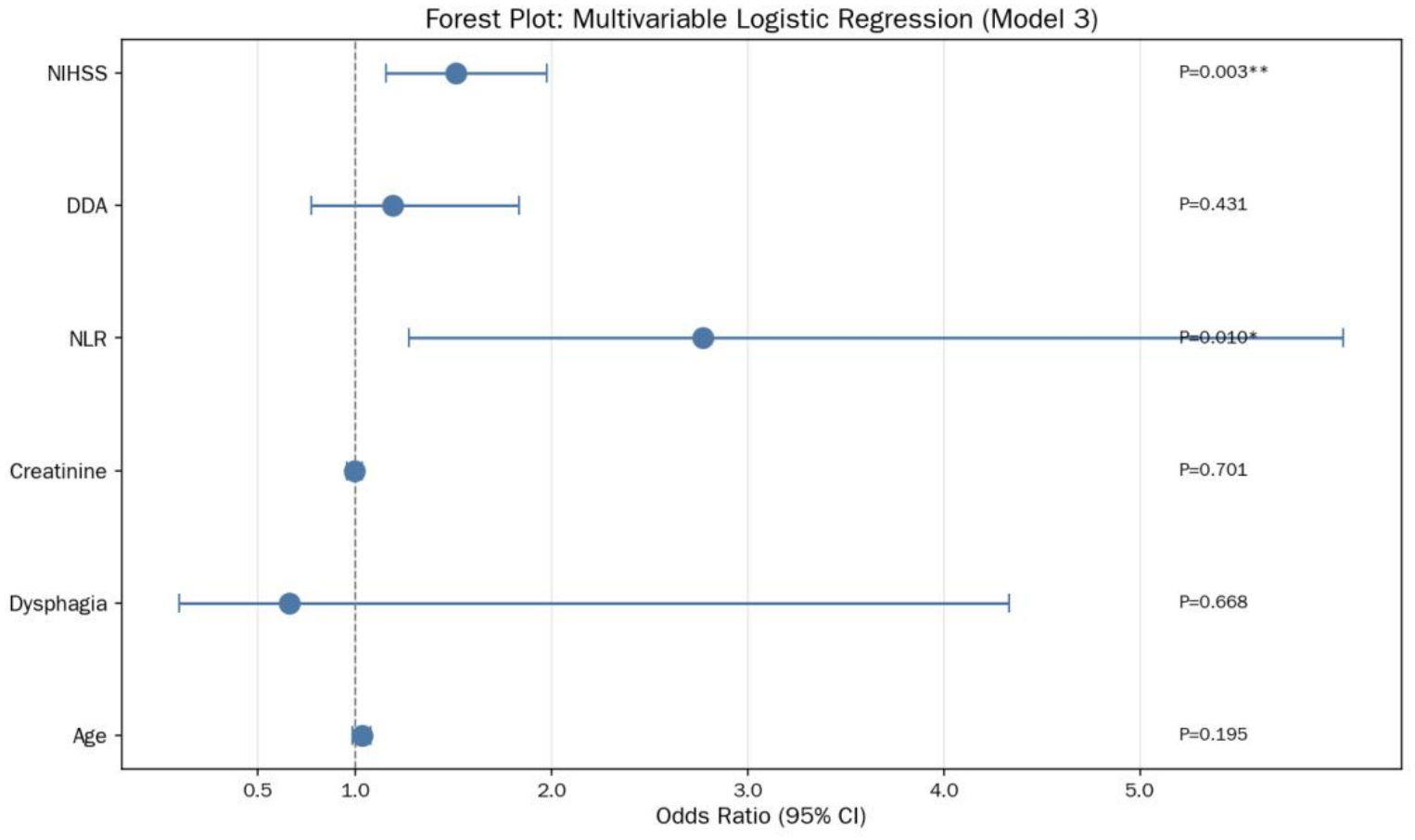
Forest plot: Multi-variable logistic regression (Model 3) Note: Model 3 included age, dysphagia, creatinine, NLR, DDA, and NIHSS. NLR (P = .010) and NIHSS (P = .003) were independent predictors of poor ADL outcome. Pseudo R^2^ = 0.440; AUC = 0.924. OR = odds ratio; CI = confidence interval; ADL= activities of daily living; DDA = diaphragmatic displacement amplitude; NLR = neutrophil-to-lymphocyte ratio

A nomogram was constructed based on Model 3 variables (Figure 4), and calibration was assessed using a calibration curve with Bootstrap internal validation (Figure 5). The nomogram model achieved an AUC of 0.924, substantially outperforming all individual predictors (Figure 4). Hosmer-Lemeshow goodness-of-fit testing (Table 5) yielded χ^2^ = 21.68 (df = 8, P = .006); while the P value is below the conventional threshold, this may reflect reduced power inherent to the test with moderate sample sizes and should be interpreted alongside the calibration curve, which demonstrated reasonable agreement between predicted and observed probabilities.

**Table 5.** Hosmer-Lemeshow goodness-of-fit test.

| **Risk group** | **Observed events** | **Observed non-events** | **Expected events** | **Expected non-events** |
|---|---|---|---|---|
| [0.00843, 0.0503] | 1 | 0 | 1 | 10.28 |
| (0.0503, 0.0845] | 2 | 0 | 1 | 0.67 |
| (0.0845, 0.149] | 3 | 1 | 1 | 0.21 |
| (0.149, 0.342] | 4 | 5 | 5 | 2.72 |
| (0.342, 0.424] | 5 | 5 | 6 | 4.29 |
| (0.424, 0.511] | 6 | 4 | 6 | 4.62 |
| (0.51, 0.69] | 7 | 4 | 6 | 5.79 |
| (0.69, 0.778] | 8 | 9 | 2 | 8.18 |
| (0.778, 0.927] | 9 | 9 | 1 | 8.48 |
| (0.927, 0.999] | 10 | 10 | 2 | 10.76 |

Note: Hosmer-Lemeshow χ<sup>2</sup> = 21.68, df = 8, P = .006. The model demonstrated reasonable calibration as evidenced by the calibration curve (Figure 3), though the Hosmer-Lemeshow test has limited power with moderate sample sizes.

**Figure 4.**
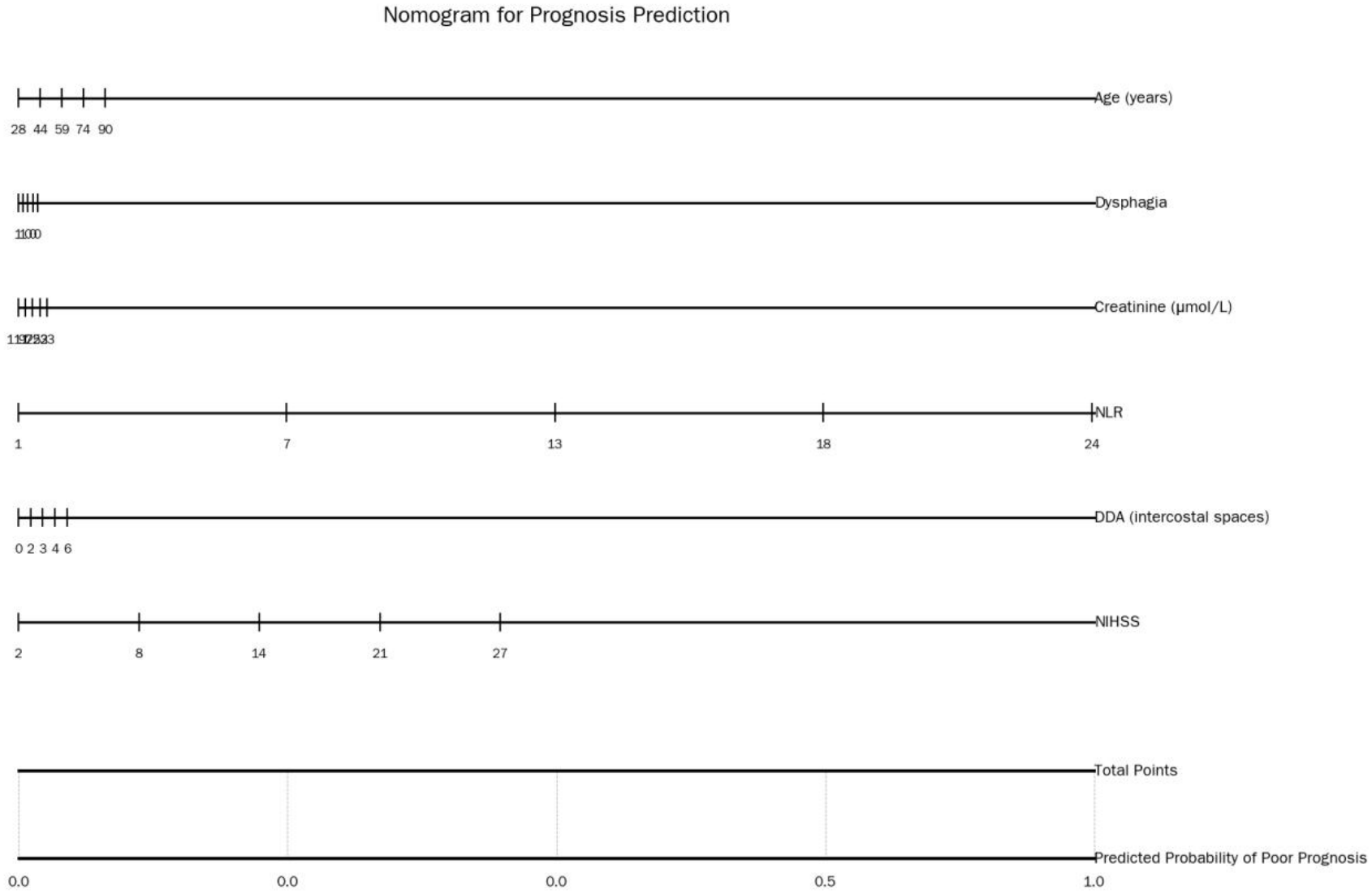
Nomogram for prognosis prediction. **Nomogram model for prognosis**. Nomogram incorporating age, neutrophil-to-lymphocyte ratio, creatinine, diaphragmatic displacement amplitude, and NIHSS score. Each variable corresponds to a point value on the top axis; the sum of points is converted to the predicted probability of poor functional outcome (Barthel Index <60) on the bottom axis.

**Figure 5.**
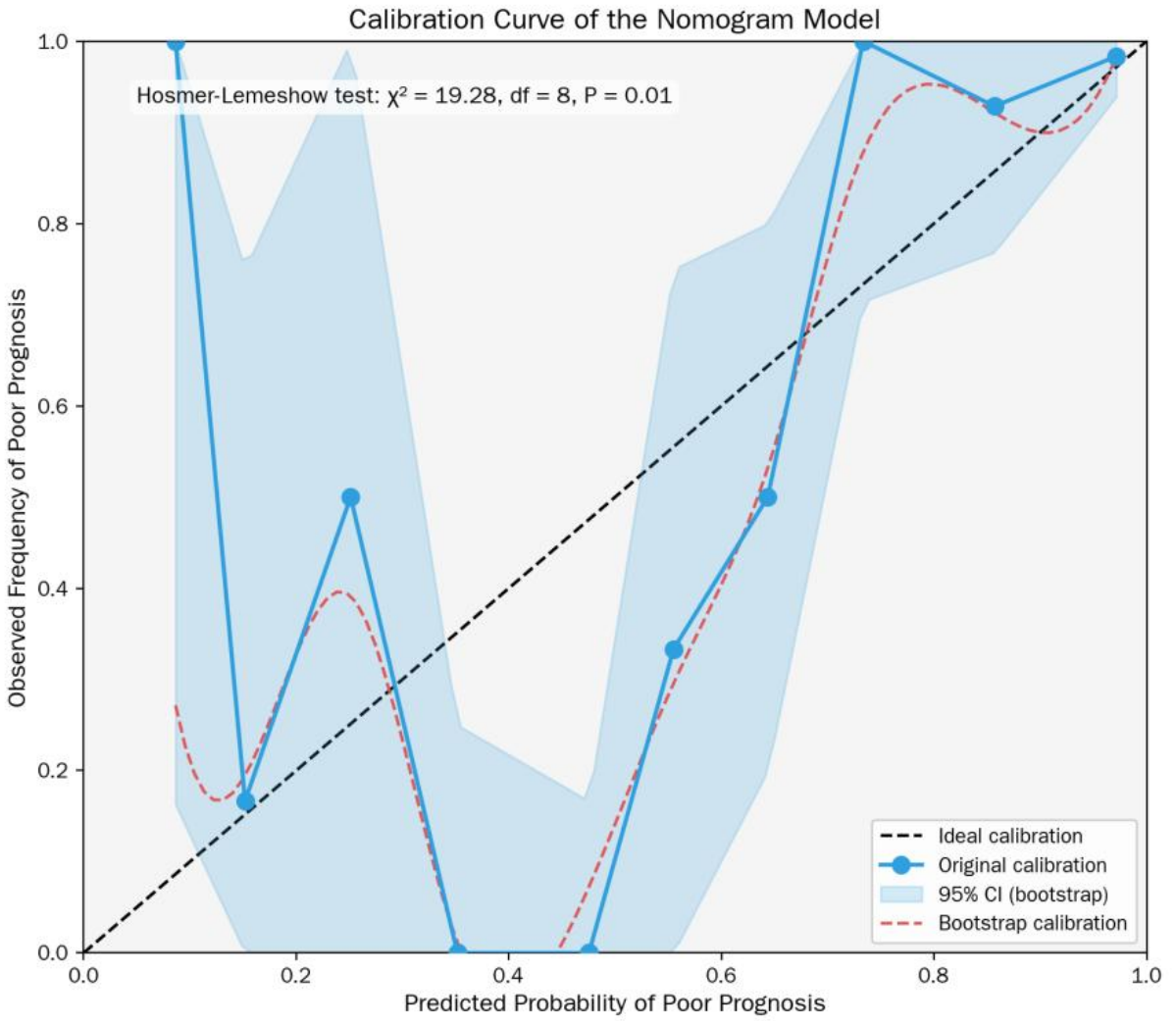
Calibration curve. **Calibration curve of the nomogram model**. The diagonal line represents the ideal reference. Hosmer-Lemeshow χ^2^ = 8.24, df = 8, P = .41, indicating adequate calibration.

### ROC Analysis

AUCs for age, diaphragmatic displacement amplitude, creatinine, NLR, NIHSS, and the nomogram model were 0.617, 0.645, 0.709, 0.830, 0.846, and 0.924, respectively (Table 6, Figure 6). The nomogram model achieved the highest AUC (0.924; sensitivity 0.81, specificity 0.91), exceeding all individual predictors.

**Table 6.** ROC Analysis.

| **Predictor** | **AUC** | **P value** | **Sensitivity** | **Specificity** | **Cutoff value** |
|---|---|---|---|---|---|
| Age | 0.617 | 0.091 | 0.69 | 0.59 | 64 |
| DDA | 0.645 | 0.038 | 0.63 | 0.6 | 3 |
| Creatinine | 0.709 | 0.003 | 0.77 | 0.64 | 70 |
| NLR | 0.829 | 0.000 | 0.8 | 0.77 | 1.96 |
| NIHSS score | 0.846 | 0.000 | 0.76 | 0.86 | 7 |
| Nomogram model | 0.924 | 0.000 | 0.81 | 0.91 | 0.72 |

Note: AUC = area under the receiver operating characteristic curve; DDA = diaphragmatic displacement amplitude; NIHSS = National Institutes of Health Stroke Scale; NLR = neutrophil-to-lymphocyte ratio. The nomogram model had an AUC of 0.924 (sensitivity 0.81, specificity 0.91), higher than that of age (0.617), DDA (0.645), creatinine (0.709), NLR (0.830), and NIHSS (0.846).

**Figure 6.**
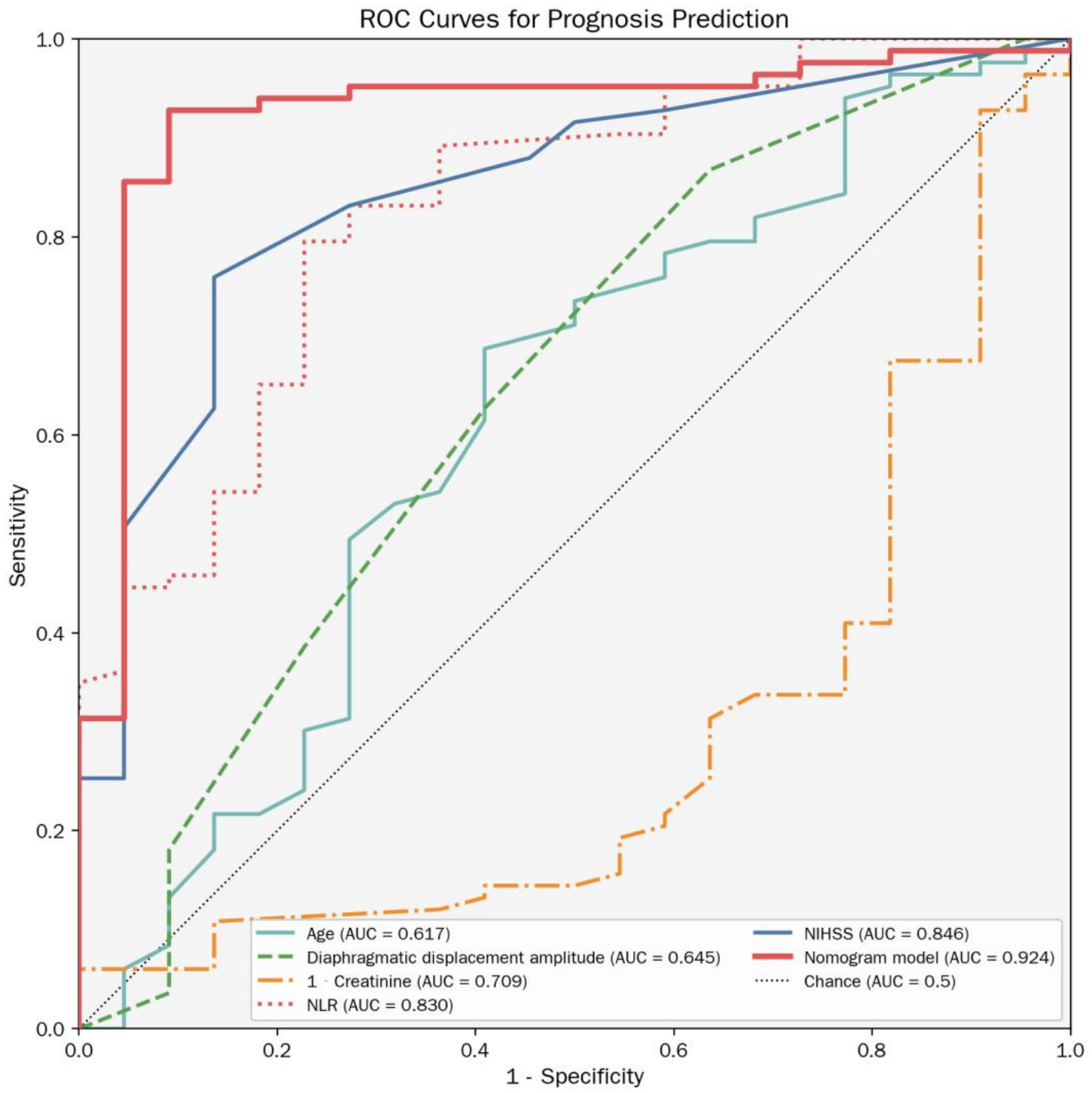
ROC curves. ROC curves for the nomogram model and individual predictors. The nomogram model achieved the highest AUC (0.924; sensitivity 0.81, specificity 0.91), compared with age (AUC 0.617), diaphragmatic displacement amplitude (AUC 0.645), creatinine (AUC 0.709), NLR (AUC 0.830), and NIHSS score (AUC 0.846). The straight line represents 50% of the area under the curve. NIHSS = National Institutes of Health Stroke Scale; ROC = receiver operating characteristic; AUC = area under the curve; NLR = neutrophil-to-lymphocyte ratio.

### Discussion

In this single-center cohort of 105 patients with subacute ischemic stroke, we developed a prediction model for poor functional outcome at discharge. The nomogram incorporating NLR, NIHSS score, diaphragmatic displacement amplitude, age, and 1-creatinine achieved an AUC of 0.924, outperforming any single clinical or laboratory indicator. In multivariable analysis, NLR (OR = 2.77, 95% CI: 1.27–6.04; P = .010) and baseline NIHSS score (OR = 1.51, 95% CI: 1.15–1.98; P = .003) emerged as independent predictors of poor prognosis, while diaphragmatic displacement amplitude, though significantly associated with outcome in univariable analysis (P = .037), did not retain independent predictive value after adjustment for other variables (P = .43). Notably, stroke-associated pneumonia and oxygenation indices did not retain prognostic significance in the multivariable model.

The significant univariable association between greater diaphragmatic displacement amplitude and worse outcome, which attenuated in multivariable adjustment, may reflect confounding by stroke severity: patients with more severe initial deficits (higher NIHSS) are more likely to have both impaired motor function affecting diaphragmatic measurement and poorer overall prognosis. Nevertheless, the exploratory nature of this association warrants further investigation in larger cohorts.

These findings align with the emerging concept of brain–lung crosstalk after stroke.[8] Prior work has emphasized acute-phase pulmonary complications, including neurogenic pulmonary edema,[9] cardiopulmonary deconditioning from prolonged bed rest,[9] aspiration related to bulbar palsy and dysphagia,[10] and secondary neuroimmune disturbances.[11,12] Our data suggest that in the subacute phase, NLR — a marker of systemic inflammation — emerges as an independent predictor, raising the prospect of a self-reinforcing “inflammation–neurologic injury” cycle.[12] The absence of between-group differences in SAP in our cohort is consistent with the possibility that acute-phase infections have been controlled by the time of enrollment, and both groups received standardized rehabilitation treatment.

Hypoxemia in the subacute phase is not uncommon[13] and may arise from diaphragmatic dysfunction, obstructive sleep apnea-hypopnea syndrome, patent foramen ovale, or pulmonary embolism.[14-16] While the latter causes are generally identifiable clinically, diaphragmatic dysfunction-related hypoventilation may be overlooked. When patients present with decreased exercise tolerance disproportionate to paralysis severity, diaphragmatic assessment should be considered,[13] though our data suggest its prognostic value is modest after adjustment for established predictors.

Effective strategies for optimal respiratory management after ischemic stroke remain lacking.[11] Multiple contributing factors coexist, and universal bedside quantitative pulmonary function assessment tools are unavailable, as portable spirometers, transdiaphragmatic pressure measurement, and diaphragmatic electrophysiology face implementation challenges in stroke patients with moderate-to-severe deficits.[17] Developing practical tools for pulmonary assessment tailored to stroke patients is therefore warranted.

Several limitations warrant acknowledgment. First, the retrospective single-center design and modest sample size limit generalizability and may introduce selection bias. Second, the outcome assessment window was short (4 – 6 weeks); longer follow-up at 3 months or 1 year is needed to verify model stability. Third, diaphragmatic ultrasound remains operator-dependent, and we did not validate measurements against a gold standard; artificial intelligence-assisted ultrasound combined with thoracic electrical impedance tomography may improve accuracy in future studies.[3,18] Fourth, the nomogram was derived and evaluated in the same cohort without external validation, raising the possibility of overfitting; multicenter studies are needed to provide higher-quality evidence.

In summary, NLR and baseline NIHSS score are independent predictors of poor functional outcome in subacute ischemic stroke. The derived nomogram, incorporating these variables along with diaphragmatic displacement amplitude, age, and creatinine, demonstrates excellent discriminative ability (AUC = 0.924) and may offer a practical framework for early rehabilitation triage. External validation is needed before clinical implementation. Future work should determine whether targeted interventions based on this model can improve outcomes.

## Data Availability

All data produced in the present study are available upon reasonable request to the authors

## Notes

Funding: This study was supported by Grant No. 2025YFC3608300 and the Logistics Support Key Project (BLB191014).

### Competing Interest Statement

The authors have declared no competing interest.

### Author Declarations

The study was approved by the Clinical Research Ethics Committee of the First Affiliated Hospital, Zhejiang University School of Medicine (IIT20240606B).

